# Development and external validation of deep learning models that predict breast cancer receptor status from routine histology: performance, calibration and domain shift in a Nepali archive

**DOI:** 10.64898/2026.12.21.26371181

**Authors:** Vishesh Rajbhandari, Subhani Upadhyaya, Sujanyaa Amatya, Roji Raut, Bandana Satyal, Dibesh Karmacharya

## Abstract

Breast cancer treatment depends on three markers: estrogen receptor (ER), progesterone receptor (PR) and human epidermal growth factor receptor 2 (HER2). They are measured by immunohistochemistry (IHC), which is not reliably available in many low- and middle-income countries. Deep learning models can predict these markers from routine hematoxylin and eosin (H&E) slides, but they are rarely tested outside the population and scanner they were trained on, and we found no such test in South Asia. We trained attention-based multiple instance learning models on 881 slides from The Cancer Genome Atlas, using image features from the UNI pathology foundation model. We then tested them once, with no adjustment, on 387 slides from 364 cases at a diagnostic laboratory in Kathmandu. We trained two HER2 models: one used IHC results alone, and the other also used fluorescence in situ hybridization (FISH) to settle equivocal cases. Case-level areas under the receiver operating characteristic curve (AUCs) were 0.768 (95% CI 0.720 to 0.814) for ER, 0.693 (0.636 to 0.747) for PR, 0.718 (0.645 to 0.784) for HER2 with FISH and 0.620 (0.540 to 0.702) for HER2 with IHC alone. Average ER and PR predictions matched the Nepali positive rates, but individual scores were too extreme. ER was positive in 48.2% of Nepali slides and 79.3% of training slides, and different positivity cut-offs did not explain the gap. The image features also strongly recorded where and when each slide was made. In an exploratory review of eight slides, a pathologist could not determine receptor status from H&E but found the model-highlighted regions plausible on all eight, even where the prediction was wrong. Models trained on public, mainly North American slides keep a moderate signal in a Nepali archive. After local recalibration, they could help prioritize receptor testing where IHC is limited.

**Author summary:** Breast cancer treatment depends on three markers in the tumor. The laboratory test that measures them is not reliably available in many low- and middle-income countries, but almost every breast biopsy is stained with a routine dye and can be scanned. We asked whether computer models that read these routine slides could predict the three markers in patients very different from those they learned from. We trained the models on a large public collection of slides, mostly from North America, and tested them once, with no adjustment, on 387 slides from a diagnostic laboratory in Kathmandu, Nepal. The models did moderately well. The best one, for the estrogen receptor, ranked a positive case above a negative one about three times in four. Fewer Nepali tumors were hormone receptor positive, and different laboratory cut-offs did not explain this. The image features also strongly recorded which hospital and year a slide came from. A pathologist who reviewed eight slides could not tell receptor status from the routine stain alone, yet found the areas the models highlighted plausible. Once adjusted on local slides, tools like these could help laboratories where receptor testing is scarce decide which cases to test first.

## Introduction

Breast cancer is the most frequently diagnosed cancer in women worldwide [1]. Treatment depends on three markers: estrogen receptor (ER), progesterone receptor (PR) and human epidermal growth factor receptor 2 (HER2) [2]. ER-positive tumors can be treated with endocrine therapy and HER2-positive tumors with anti-HER2 therapy. Tumors negative for all three are treated mainly with chemotherapy.

ER and PR are hormone receptors in the tumor cell nucleus, and tumors that carry them tend to depend on estrogen to grow. HER2 is a growth receptor on the cell surface; when its gene is amplified, the cells make far too much of it and the tumor tends to grow faster [2]. All three are measured on tissue sections by immunohistochemistry (IHC), which stains the receptor protein so that a pathologist can judge how many tumor cells carry it and how strongly. For HER2, a moderate result (IHC 2+) is called equivocal, because it is neither clearly positive nor clearly negative. These cases are settled by in situ hybridization (ISH), usually fluorescence in situ hybridization (FISH), which tests whether the HER2 gene itself is amplified [3–5]. Reliable results depend on controlled tissue fixation, validated assays and trained pathologists, and where resources are limited, a gap in any of these can delay testing or stop it [6,7]. IHC can also be wrong: in one large study, a model that read hematoxylin and eosin (H&E) slides flagged suspicious cases, and re-examining them uncovered misdiagnosed receptor results [8]. H&E staining, by contrast, is done on almost every diagnostic biopsy.

In routine practice, receptor status is read from IHC, not from the H&E slide. But if receptor expression leaves traces in how the tissue looks, a model that reads H&E could help laboratories where testing is slow, unavailable or done only for some cases. It would not replace IHC, but it could aid in flagging cases where predicted and reported status disagree [8], or help decide which archived blocks to test first.

Several groups have predicted receptor status from H&E images [9–13]. Others have predicted molecular subtype [14] and molecular markers in other cancers [15,16]. The performance of these kinds of studies is usually given as the area under the receiver operating characteristic curve (AUC), where 0.5 is chance and 1 is perfect. For ER, PR and HER2, one study reported AUCs of 0.89, 0.81 and 0.79 on an independent Australian cohort [10], and another reported 0.86, 0.75 and 0.60 on test sets from a hospital and a laboratory [12]. More recent work has used a pathology foundation model [17] and tested a commercial product at five sites in the United Kingdom and the United States [18].

Most of this work uses multiple instance learning (MIL). A whole-slide image is cut into small patches, and the model combines them into one prediction for the slide [19,20]. In attention-based MIL (ABMIL), the model learns a weight for each patch, so it can show which areas counted most. The patches are increasingly described by foundation models such as UNI, a vision transformer trained with DINOv2 on more than 100 million patches from over 100,000 H&E slides [21,22].

Much less is known about how these models perform in a different clinical setting. Many were trained and tested within a single public collection, most often The Cancer Genome Atlas (TCGA) [23], yet models are sensitive to differences in staining, scanners and case mix between laboratories [24]. They can even learn to recognize the hospital that submitted a slide [25], and current foundation models strongly encode the laboratory of origin [26,27]. A high AUC does not settle the question either, because a model’s scores can shift on new data while its AUC stays the same [28].

The study closest to ours was done in Haiti. An ABMIL model trained on TCGA had an ER AUC of 0.846 in TCGA cross-validation but 0.671 on Haitian slides. A model trained on 3,448 local slides recovered part of the loss [29]. That study covered ER only, and most of its Haitian blocks were cut and stained in Boston. South Asian patients are largely missing from this kind of work, even though they tend to be younger and to have more receptor-negative disease [30–33]. To our knowledge, no H&E-based receptor model has yet been tested on patients from Nepal, so it is unknown whether models built on Western slides hold up there.

We trained ABMIL models on TCGA breast cancer (TCGA-BRCA) slides to predict ER, PR and HER2 status. We tested them once, with no further tuning, on 387 labeled slides from a diagnostic laboratory in Kathmandu, Nepal. We then asked four questions. Do the predicted probabilities match the observed positive rates? Do different positivity cut-offs explain why fewer Nepali tumors are hormone receptor positive? What do the image features record about where and when a slide was made? And do the areas the models focus on look plausible to a pathologist?

## Materials and methods

### Study design and reporting

This retrospective study trained diagnostic models on one cohort and tested them on another. All training, tuning and checkpoint selection used TCGA-BRCA. The external cohort came from Intrepid Cancer Diagnostics (ICD), a diagnostic laboratory in Kathmandu, and no ICD label or model output on ICD informed any modeling decision. ICD slides were used only to set the technical adjustments needed to read and segment them, without looking at their labels, and we applied the models to ICD once. The calibration, cut-off and feature-space analyses and the pathologist review were added afterwards to help interpret the results, and they did not change any model. S1 Text gives further detail on methods and results. We report the study following the TRIPOD+AI statement [34] (S1 Checklist).

The evaluation has three tiers. The first is the reference standard: the ER, PR and HER2 results that ICD pathologists had reported from IHC in routine care, for accession years 2013 to 2016 and 2018 to 2020. The second is the external test, where we compared the predictions of the TCGA-trained models with those results. The third is an exploratory review, where one pathologist judged attention heatmaps from eight slides. This third tier describes where the models looked. It is not a second reference standard.

We trained four yes-or-no classifiers: one for ER, one for PR and two for HER2, using two definitions of the HER2 label. A second, unsupervised arm studied the same image features without using receptor labels (Fig 1).

**Fig 1.**
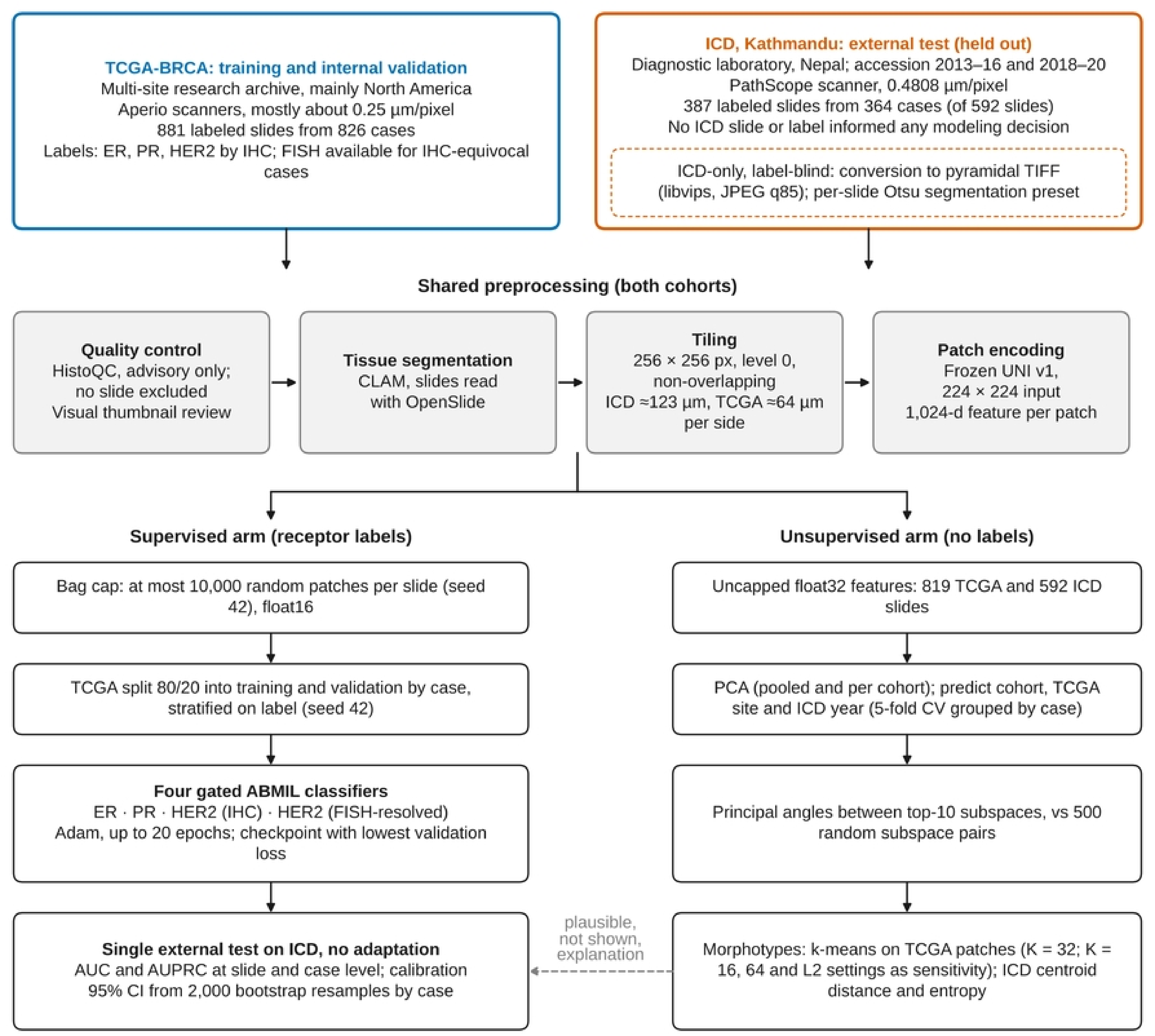
Study design. Both cohorts went through the same preprocessing. ICD slides also needed file conversion and their own segmentation preset, both set without looking at labels. The supervised arm trained four ABMIL classifiers on TCGA and applied them once to ICD. The unsupervised arm used no labels. The later pathologist review is not shown. The dashed arrow marks that the unsupervised findings are a plausible explanation for the external results, but not a demonstrated one.

### Ethics statement

The study was approved by the Ethical Review Board of the Nepal Health Research Council (NHRC; proposal ID 416/2026, approved 7 August 2026) and was conducted in accordance with the Declaration of Helsinki. Individual informed consent was not obtained because the study used only anonymized archival slides and receptor results from routine care. ICD slides and receptor results were used with the permission of Intrepid Cancer Diagnostics under a data-sharing agreement, and no identifying information left the laboratory. TCGA-BRCA data are publicly available through the Genomic Data Commons under its data-use policies [35].

### Cohorts

We downloaded TCGA-BRCA diagnostic slides (formalin-fixed, paraffin-embedded) [23] from the NCI Genomic Data Commons [35]. There were 959 unique slides from 902 cases. Of these, 881 slides from 826 cases were in the clinical files we downloaded, and we used them for development (Fig 2).

**Fig 2.**
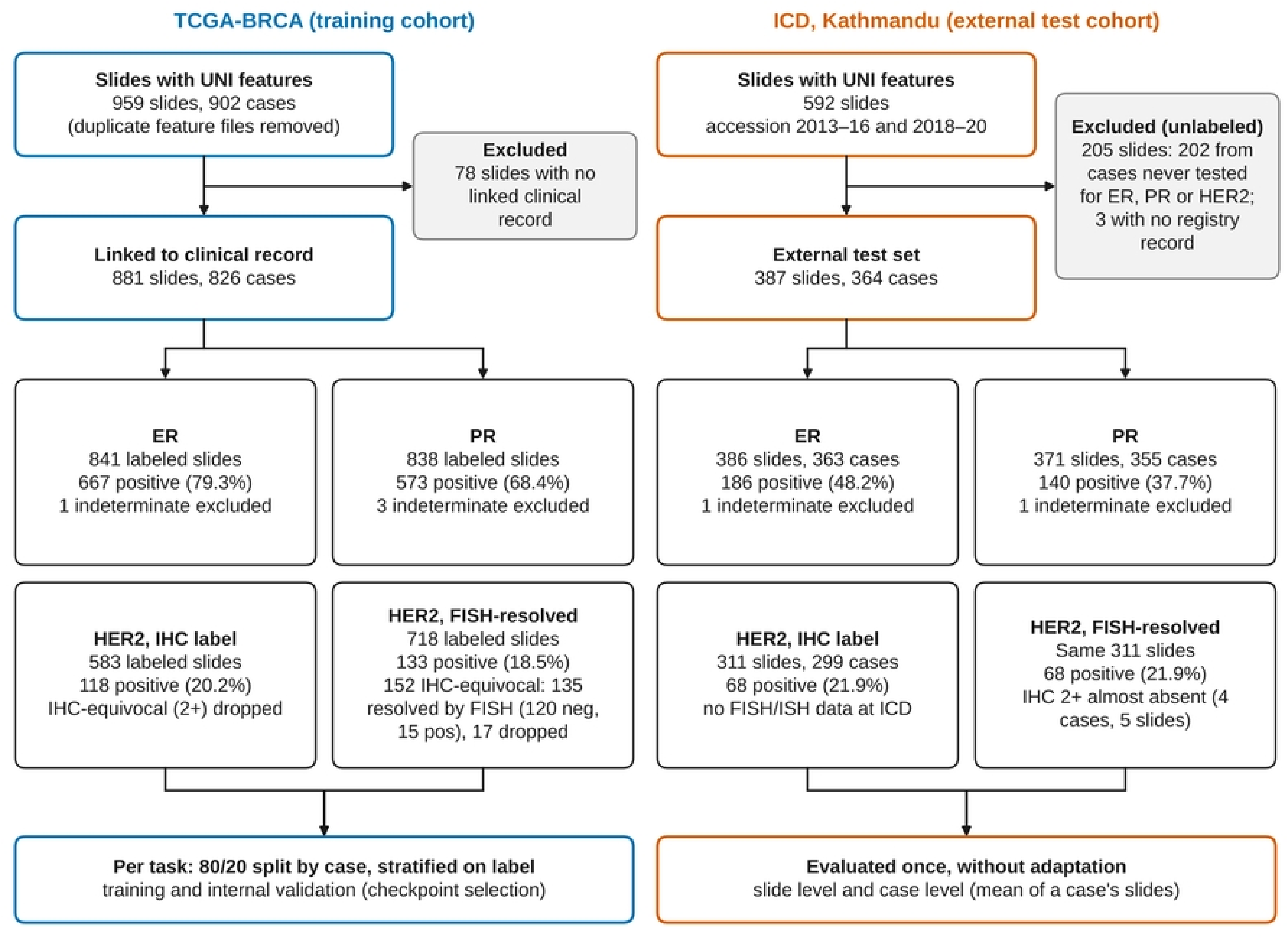
Cohort and label flow. Slides and cases at each step for the training cohort (TCGA-BRCA, left) and the external test cohort (ICD, right), and the labeled slides for each task. Indeterminate receptor results were treated as missing. Both HER2 tasks were tested on the same 311 ICD slides.

From ICD, we had image features for 592 slides from accession years 2013 to 2016 and 2018 to 2020; no slides from 2017 had been digitized. Of these, 387 slides from 364 cases had a receptor result and formed the test set. ICD slides were scanned on a PathScope scanner at 0.4808 µm per pixel, and TCGA slides mostly on Aperio scanners at about 0.25 µm per pixel. Slides from the same case share one label, and we kept them together in every analysis.

We did not calculate a sample size in advance; we used all eligible slides, and the confidence intervals show the precision this gave.

### Labels

For ER and PR, we used results recorded as positive or negative. Indeterminate and missing results were left out of that task, and no labels were imputed. ICD labels came from the laboratory’s IHC registry, matched to slides by six-digit accession number. All results in both cohorts were recorded in routine care before this study began, so no one who reported them had seen a model prediction.

HER2 needed two definitions because TCGA has FISH results and ICD does not. The IHC-only label (her2_ihc) drops equivocal (IHC 2+) results in both cohorts, except four ICD cases that were scored IHC 2+ but reported as positive. The FISH-resolved label (her2_fish) gives TCGA equivocal cases their FISH result, as in clinical practice [4,5], and drops those still unresolved. This raised the number of labeled TCGA slides from 583 to 718. The ICD test set was the same for both: 311 slides from 299 cases. It contains almost no IHC 2+ cases, which are the hardest to call, so both HER2 results are probably better than they would be in routine use.

### Slide processing and feature extraction

We checked every slide by eye and ran HistoQC [36], which flags slides with problems such as blur, folds or pen marks but does not remove them. On review, none of the flagged slides had artifacts severe enough to affect the analysis, so no slide was excluded. CLAM (clustering-constrained attention multiple instance learning) [20], which reads slides with OpenSlide [37], found the tissue and cut it into non-overlapping patches of 256 × 256 pixels at full resolution (S1 Fig). ICD slides first had to be converted to pyramidal TIFF, which added a round of JPEG compression. They were also stained more faintly, so they needed their own segmentation preset.

Because the two scanners captured images at different resolutions, the same 256-pixel patch covered a different area of tissue in each cohort. An ICD patch is about 123 µm wide and a typical TCGA patch about 64 µm. Cohort and patch scale are therefore almost completely confounded.

The UNI v1 model [21], used without further training, turned each patch into 1,024 numbers (features). We checked the feature files before training (S2 Fig). To keep training feasible on the computing resources available, we limited each slide to at most 10,000 patches, drawn at random from across the whole section. This cap affected 89.0% of the labeled TCGA slides but only one ICD test slide.

### Model and training

Each classifier was a gated ABMIL model [19], built with CLAM’s single-branch model with instance clustering turned off.

We split the TCGA slides 80/20 into training and internal validation sets. The split was made by case, so no patient appeared in both sets, and it kept the share of positive cases similar. Each task was split on its own labeled slides. The training and validation sets held 673 slides (631 cases) and 168 slides (158 cases) for ER, 670 (629) and 168 (157) for PR, 464 (435) and 119 (109) for her2_ihc, and 572 (536) and 146 (133) for her2_fish. We trained each model for up to 20 epochs with class-weighted sampling and kept the checkpoint with the lowest validation loss. S1 Table gives the full configuration.

### Evaluation

The main measure was the AUC on the ICD cohort. We calculated it per slide and per case, where a case’s prediction is the mean of its slides’ predictions. We also report the area under the precision-recall curve (AUPRC), which should be read against its chance level, the positive rate [38]. The 95% confidence intervals came from 2,000 bootstrap resamples drawn by case. We compared the two HER2 models with a paired bootstrap of the difference in AUC.

A model’s score becomes a positive or negative call only once a decision threshold is chosen. Validation-set predictions were not saved during training, so we did not set a threshold on TCGA. We therefore report every model at the default threshold of 0.5, which was fixed before testing, and, for comparison, sensitivity, specificity and accuracy at the Youden-optimal threshold chosen on the test set itself [39], which gives optimistic upper bounds. At both thresholds, we measured agreement between the model and the routine pathologist labels with Cohen’s kappa (κ), where 0 is chance and 1 is perfect. The exact McNemar test showed whether errors leaned toward false positives or false negatives. Confidence intervals for these statistics came from the same case-level bootstrap as the AUCs, with the threshold held fixed. Finally, we compared case-level AUCs between accession years 2013 to 2016 and 2018 to 2020, the periods on either side of 2017, from which no slides were digitized.

Calibration asks whether predicted probabilities match how often slides are actually positive [40]. We compared the mean prediction with the observed positive rate. We also calculated the Brier score and the calibration slope, where 1 is ideal and lower values mean the scores are too extreme.

To see whether different positivity cut-offs explain the gap in hormone receptor prevalence, we compared receptor calls with the staining percentages recorded in both cohorts.

### Unsupervised analysis of the feature space

This arm used all patches (no cap) from 1,411 slides: 819 from TCGA and 592 from ICD. We ran principal component analysis (PCA) on each slide’s mean features, for both cohorts together and for each alone. We then used logistic regression on the leading components to test whether they reveal a slide’s cohort, its TCGA hospital (tissue source site) or its ICD accession year. This used five-fold cross-validation grouped by case. To measure how much the cohorts overlap, we calculated the principal angles between their top-10 subspaces and compared them with 500 pairs of random subspaces.

We also asked whether tissue patterns learned from TCGA describe ICD tissue. We clustered TCGA patches into 32 groups (morphotypes) and assigned patches from both cohorts to the nearest group. We compared how closely each slide’s patches fitted their groups. On slides matched for tissue area, we also compared how varied the groups were (Shannon entropy). S1 Text describes the sensitivity analyses.

### Pathologist review of attention heatmaps

One pathologist reviewed attention heatmaps from eight slides through an online form. The form stated its aim: to judge whether the highlighted areas were biologically plausible and free of technical artifacts, not whether the models were clinically valid. The pathologist (BS, an author of this study) works at B & B Hospital and has also worked at ICD, so the review is not independent of the laboratory that supplied the external cohort. She took no other part in the analysis, and at the time of the review she knew nothing of the models or their results beyond what the form showed. Five slides came from the ICD test set and three from the TCGA development cohort. They were picked at random, provided that both correct and incorrect model calls were included.

For each slide, the pathologist first saw a reduced-size H&E image and was asked what receptor status it suggested and whether the slide was adequate for assessment. The next page gave the recorded status and the heatmap. It asked how plausible it was that the highlighted areas carried information about the marker, from 1 (implausible) to 5 (highly plausible). For some slides, the form also showed the 15 patches with the highest attention. We report the answers as counts, and S1 Text describes the full form.

### Software and reproducibility

Training and evaluation ran in Python 3.10 on a laptop CPU (Intel Core i5-1135G7, 16 GB RAM, no dedicated GPU). Feature extraction and the unsupervised analysis ran on Kaggle with two NVIDIA T4 GPUs. An independent rerun of the dataset build reproduced all outputs exactly.

### Use of AI tools

Claude (Anthropic) and ChatGPT (OpenAI) were used to improve the wording of some sections of the manuscript. Claude was also used as a coding assistant for parts of the analysis and plotting code, working only on tasks the authors set and under their direction. The authors reviewed and tested all AI-assisted code, checked every result and figure against the underlying data, and take full responsibility for the content.

## Results

### Cohort characteristics

Before 2016, fewer than a quarter of ICD slides had a receptor result. From 2018 onward, more than 90% did (S2 Table, S3 Fig). ER was positive in 48.2% of ICD slides and 79.3% of TCGA slides, and PR in 37.7% and 68.4%. HER2 positivity was similar (Table 1, Fig 3a). ICD slides also held far less tissue, with a median area of 24 mm² against 164 mm².

**Table 1.** Characteristics of the training (TCGA-BRCA) and external test (ICD) cohorts.

| **Characteristic** | **TCGA-BRCA (training)** | **ICD, Kathmandu (external test)** |
|---|---|---|
| Source | Multi-site research archive, mainly North America | Single diagnostic laboratory, Nepal |
| Labeled slides / cases | 881 / 826 | 387 / 364 |
| Scanner, resolution | Aperio, mostly 0.25 µm/pixel | PathScope, 0.4808 µm/pixel |
| Median tissue area per slide (IQR) | 164 mm<sup>2</sup> (78–235) | 24 mm<sup>2</sup> (11–39) |
| ER positive, n/N (%) | 667/841 (79.3) | 186/386 (48.2) |
| PR positive, n/N (%) | 573/838 (68.4) | 140/371 (37.7) |
| HER2 positive, IHC label, n/N (%) | 118/583 (20.2) | 68/311 (21.9) |
| HER2 positive, FISH-resolved label, n/N (%) | 133/718 (18.5) | 68/311 (21.9) |

Receptor rows count labeled slides. TCGA resolution was measured on a 153-slide subset. Tissue area was estimated on the feature-analysis inventory (819 TCGA and 592 ICD slides). IQR, interquartile range.

**Fig 3.**
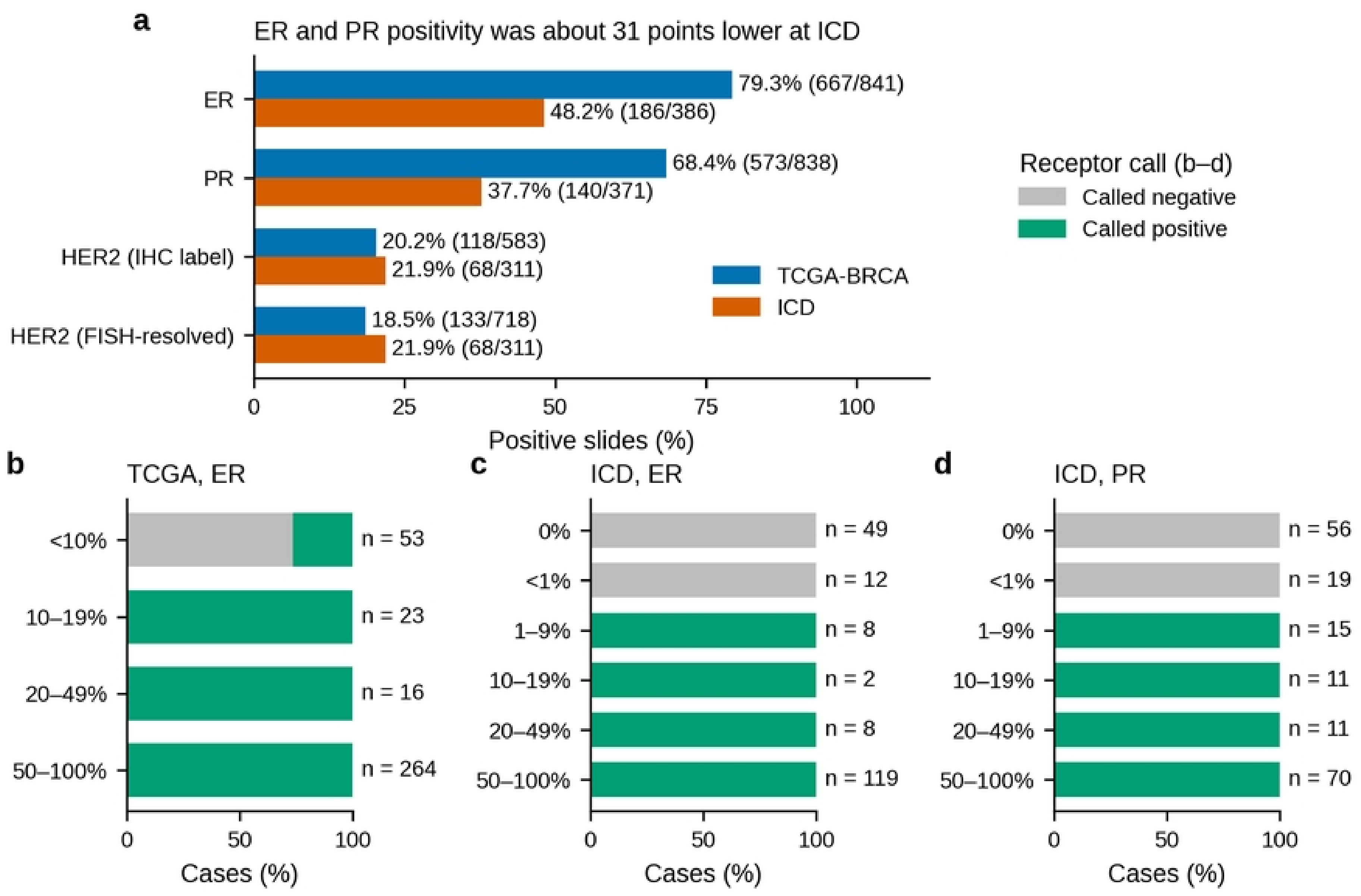
Hormone receptor prevalence and positivity cut-offs. (a) Positive slides by task in TCGA-BRCA and ICD. (b) TCGA ER calls by recorded staining band. (c, d) ICD ER and PR calls by the staining percentage given in the report, for the 295 test cases in the de-identified registry copy (accession years 2016 to 2020); 0% includes reports of no staining. At ICD, every case at 1% or more was called positive and every case below 1% negative. n, number of cases.

### External discrimination

All four models ranked ICD cases better than chance (Table 2, Fig 4; ROC curves in S7 Fig). ER did best, with a case-level AUC of 0.768 (95% CI 0.720 to 0.814). Given one positive and one negative case, the model ranks them correctly about three times in four. ER also dropped the most on the new cohort, from 0.933 on held-out TCGA slides to 0.747 on ICD slides. PR reached 0.693 (0.636 to 0.747) per case and held up better per slide, going from 0.747 to 0.701.

**Table 2.**
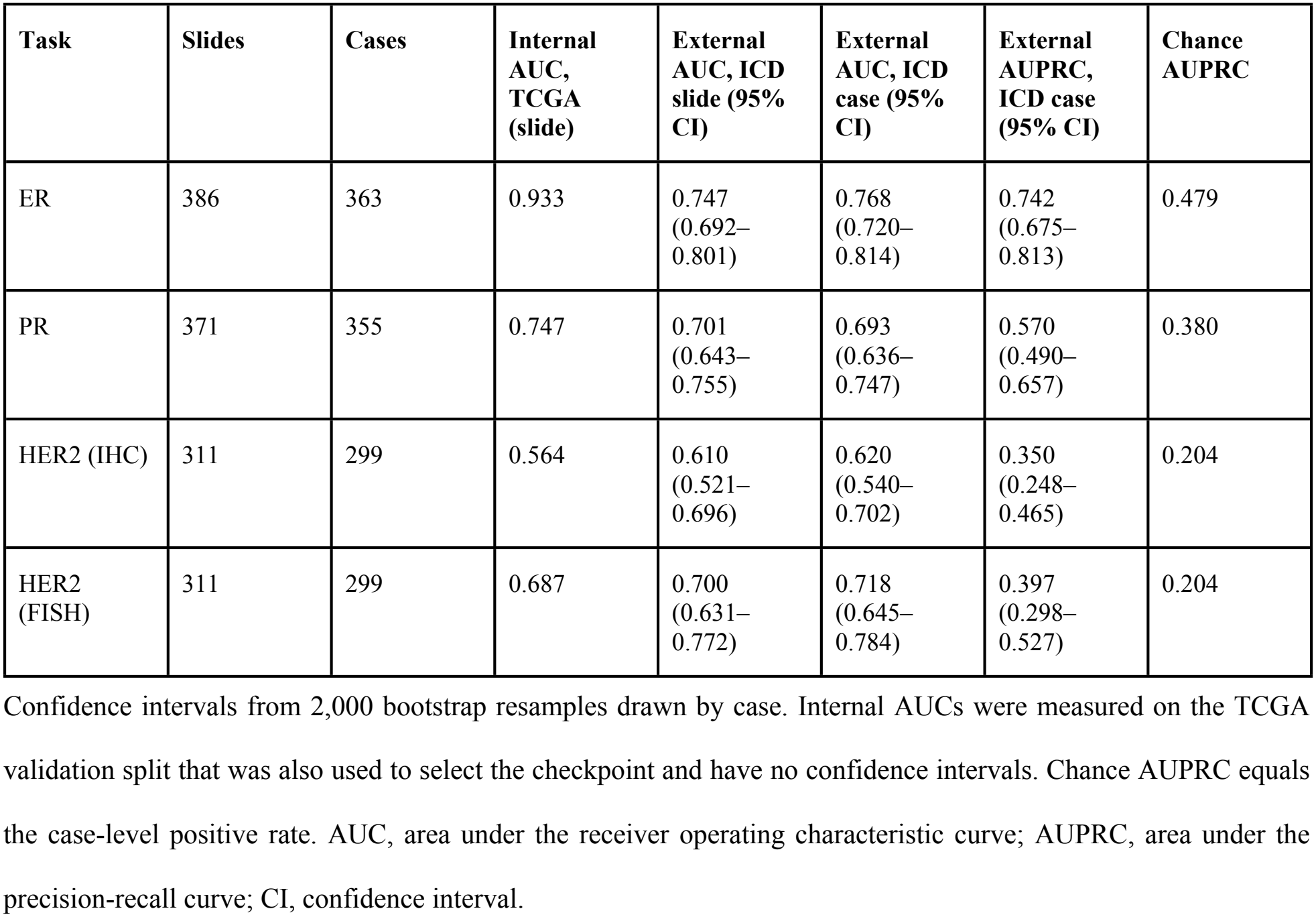
Discrimination of the four classifiers on the external ICD cohort.

**Fig 4.**
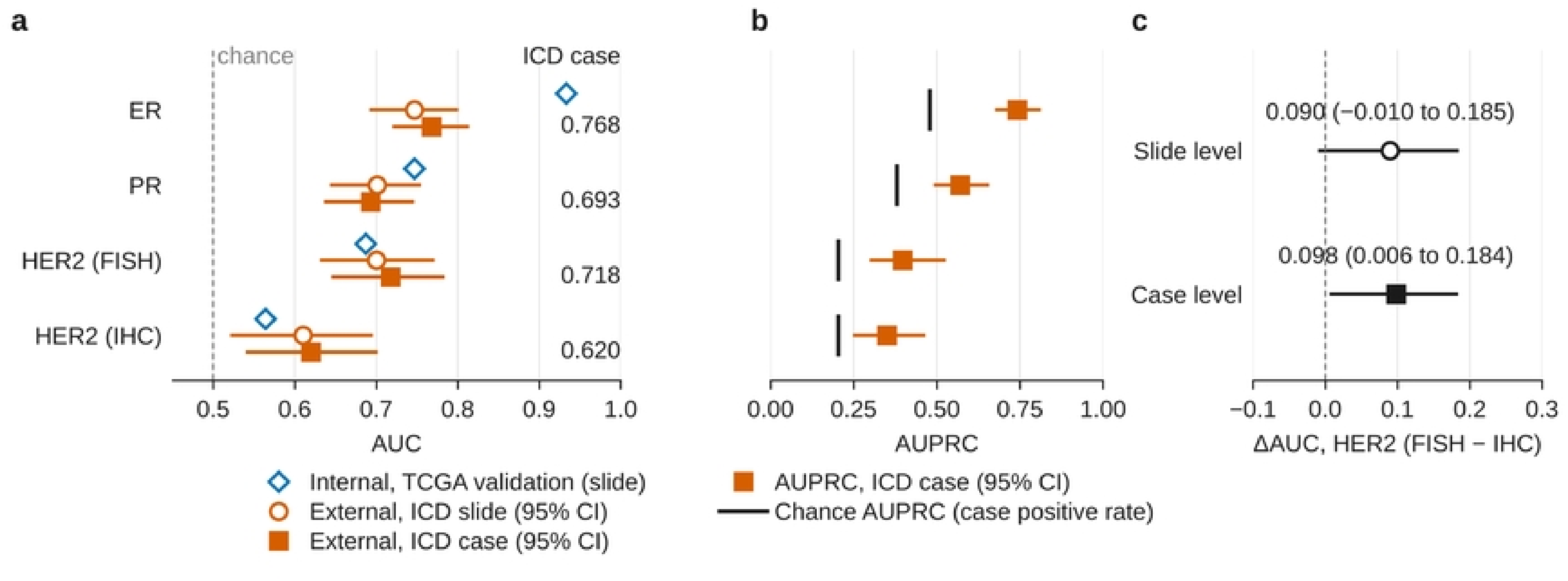
Summary of discrimination on the ICD cohort. (a) Internal AUC on TCGA validation slides and external AUC on ICD at slide and case level, with 95% confidence intervals from 2,000 case-level bootstrap resamples. (b) Case-level AUPRC on ICD against its chance level, the case-level positive rate. (c) Paired difference in AUC between the FISH-resolved and the IHC-only HER2 models on the same 311 ICD slides.

The two HER2 models differed. The FISH-resolved model reached 0.718 (0.645 to 0.784), and its AUPRC was about twice the chance level (0.397 against 0.204). The IHC-only model reached 0.620 (0.540 to 0.702), barely above chance. We kept its checkpoint from the first pass through the data, where validation loss was lowest, even though its validation AUC later peaked at 0.702. On the same cases, the FISH-resolved model was better by 0.098 in AUC (95% CI 0.006 to 0.184). Per slide, the interval just included zero (−0.010 to 0.185) (Fig 4c).

Discrimination did not differ clearly between older and newer ICD slides (S8 Table). At case level, the ER AUC was 0.694 for accession years 2013 to 2016 and 0.784 for 2018 to 2020, and the FISH-resolved HER2 AUC was 0.559 and 0.729. For every task, the 95% CI of the difference between the periods included zero. The earlier period held only 40 to 56 cases, so these comparisons could miss a real difference.

### Threshold-dependent performance

At the default threshold of 0.5, which was fixed before testing, the ER model had a sensitivity of 0.597 and a specificity of 0.760, and the PR model 0.521 and 0.749, with accuracies of 0.681 and 0.663 (Table 3). The FISH-resolved HER2 model found only 20 of 68 positive slides, because most ICD slides scored below 0.5. For these three models, the best thresholds on ICD lay between 0.25 and 0.34. We chose them on the test set, so the figures at these thresholds are upper bounds.

**Table 3.** Agreement between model calls and routine pathologist-reported receptor status on the ICD cohort, at slide level.

| **Task** | **Threshold** | **Sensitivity (95% CI)** | **Specificity (95% CI)** | **Accuracy (95% CI)** | **Cohen's κ (95% CI)** |
|---|---|---|---|---|---|
| ER | 0.344 | 0.747 (0.678–0.816) | 0.655 (0.583–0.724) | 0.699 (0.649–0.749) | 0.401 (0.299–0.498) |
| PR | 0.253 | 0.729 (0.653–0.803) | 0.593 (0.528–0.658) | 0.644 (0.593–0.694) | 0.298 (0.200–0.391) |
| HER2 (IHC) | 0.504 | 0.529 (0.403–0.667) | 0.679 (0.618–0.738) | 0.646 (0.590–0.703) | 0.168 (0.053–0.281) |
| HER2 (FISH) | 0.271 | 0.735 (0.612–0.848) | 0.601 (0.539–0.664) | 0.630 (0.574–0.686) | 0.237 (0.137–0.335) |
| ER, default | 0.500 | 0.597 (0.524–0.673) | 0.760 (0.693–0.825) | 0.681 (0.629–0.733) | 0.359 (0.251–0.462) |
| PR, default | 0.500 | 0.521 (0.431–0.610) | 0.749 (0.692–0.805) | 0.663 (0.616–0.715) | 0.274 (0.167–0.377) |
| HER2 (IHC), default | 0.500 | 0.529 (0.403–0.667) | 0.671 (0.609–0.730) | 0.640 (0.584–0.696) | 0.160 (0.046–0.274) |
| HER2 (FISH), default | 0.500 | 0.294 (0.191–0.413) | 0.881 (0.835–0.921) | 0.752 (0.700–0.803) | 0.194 (0.068–0.328) |

Reference standard: receptor status reported by ICD pathologists in routine care (386 slides for ER, 371 for PR, 311 for HER2). The first four rows use the Youden-optimal threshold, which was chosen on the test set, so they are optimistic upper bounds. The last four rows use the default threshold of 0.5, which was fixed before testing. Accuracy is the same as percent agreement. Giving every slide the more common label would give an accuracy of 0.518 for ER, 0.623 for PR and 0.781 for HER2. Intervals come from 2,000 bootstrap resamples drawn by case, with the threshold held fixed. CI, confidence interval.

At its best threshold, the ER model agreed with the routine pathologist label on 270 of 386 slides (accuracy 0.699), with a κ of 0.401 (95% CI 0.299 to 0.498). Agreement was lower for PR (κ 0.298) and for HER2 (κ 0.237 for the FISH-resolved model and 0.168 for the IHC-only model). Every model agreed more than chance would predict, but the agreement was modest. For PR and HER2, most errors were false positives (McNemar p < 0.001 for each; S3 Table).

### Calibration

On average, ER and PR predictions matched the ICD positive rates closely: 0.44 against 0.48 for ER and 0.37 against 0.38 for PR (Fig 5, S4 Fig). Training used class-weighted sampling, so the models were not expected to carry over TCGA’s higher positive rate, and this match alone says little about transfer. Individual scores, however, were too extreme. Of the 57 ER slides scored 0.9 or above, 79% were positive, and of the 71 scored below 0.1, 21% were positive. The calibration slopes were 0.47 (95% CI 0.33 to 0.64) for ER and 0.39 (0.27 to 0.53) for PR, where 1 is ideal.

**Fig 5.**
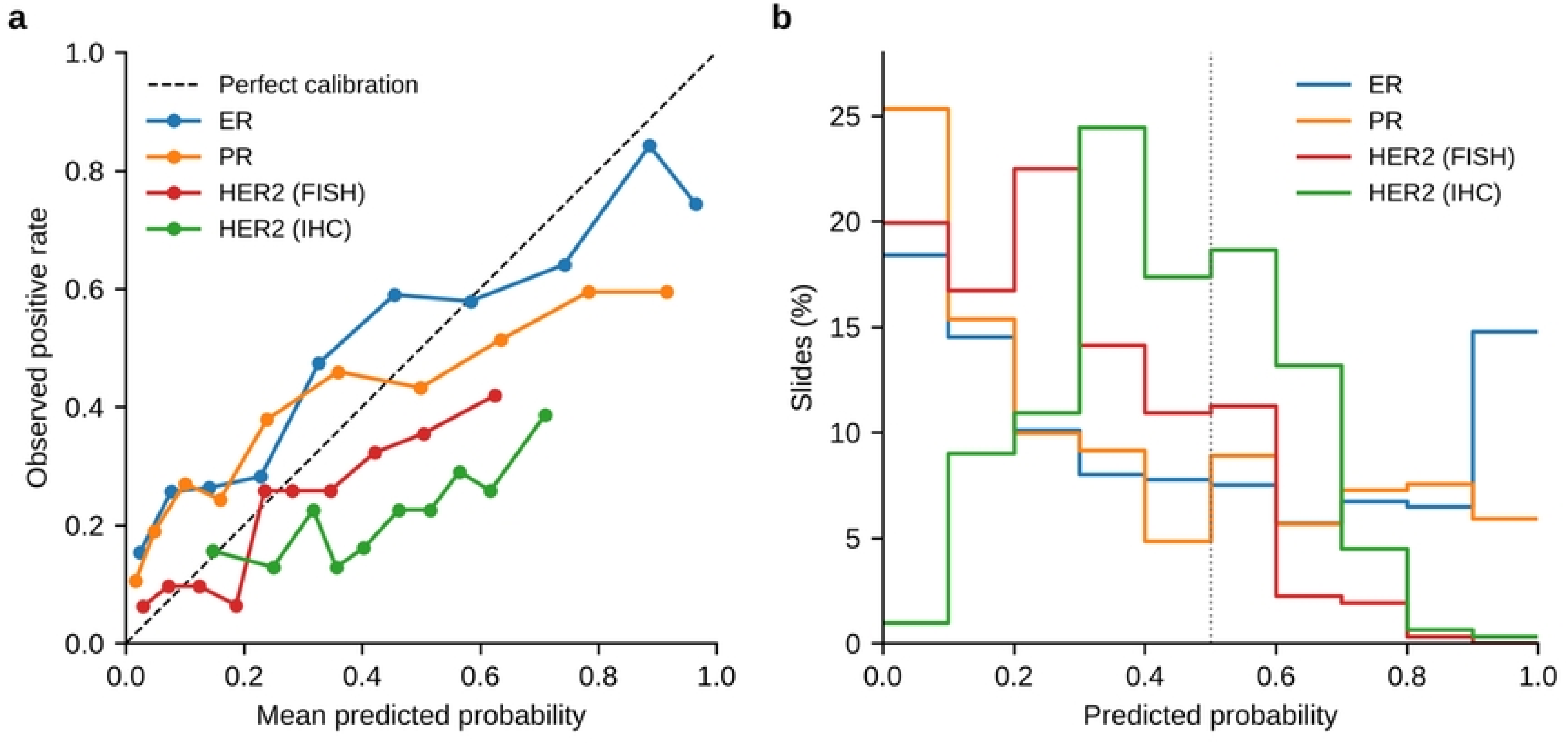
Calibration of the four classifiers on the ICD cohort, at slide level. (a) Observed positive rate against mean predicted probability, with each task’s slides sorted into ten equal-sized groups. Points on the dashed line mean perfect calibration. Points below it mean the model predicted too high, and points above it too low. (b) Distribution of predicted probabilities. The dotted line marks the default threshold of 0.5.

The FISH-resolved HER2 model was the best calibrated, with a slope of 0.71 (0.45 to 1.08). The IHC-only model scored slides too high across the whole range, with a mean prediction of 0.43 against a positive rate of 0.22, and its slope was 0.56 (0.17 to 1.02). Recalibration on local cases can correct errors like these without changing how a model ranks slides.

### The prevalence gap is not explained by positivity cut-offs

Both laboratories appear to use a cut-off below 10%, and ICD uses the 1% guideline exactly. In TCGA, every case in a staining band of 10% or more was called ER-positive, while the “<10%” band was mixed (14 of 53 positive; Fig 3b). At ICD, a staining percentage could be read for 198 ER and 182 PR test cases in the de-identified registry copy, which covers 295 of the 364 test cases (accession years 2016 to 2020). Every case with 1% or more staining was called positive, and every case with no staining or less than 1% was called negative, for both markers (Fig 3c and 3d, S4 Table). This matches the 1% cut-off of the guideline [3]. A stricter cut-off therefore cannot explain why fewer ICD tumors were positive.

### Technical factors dominate the feature space

The image features recorded, above all, where and when a slide was made. They identified the cohort almost perfectly (AUC 1.000), even among slides of similar size. They also identified the submitting hospital within TCGA (AUC 0.982) and the accession year within ICD (AUC 0.964) (Fig 6, S5 and S6 Figs, S7 Table). Hospital explained 88.7% of the variance in the first TCGA component, and year explained 60.9% in the first ICD component. The findings held in a later rerun with more slides, and with features capped exactly as for the classifiers (S5 Table).

**Fig 6.**
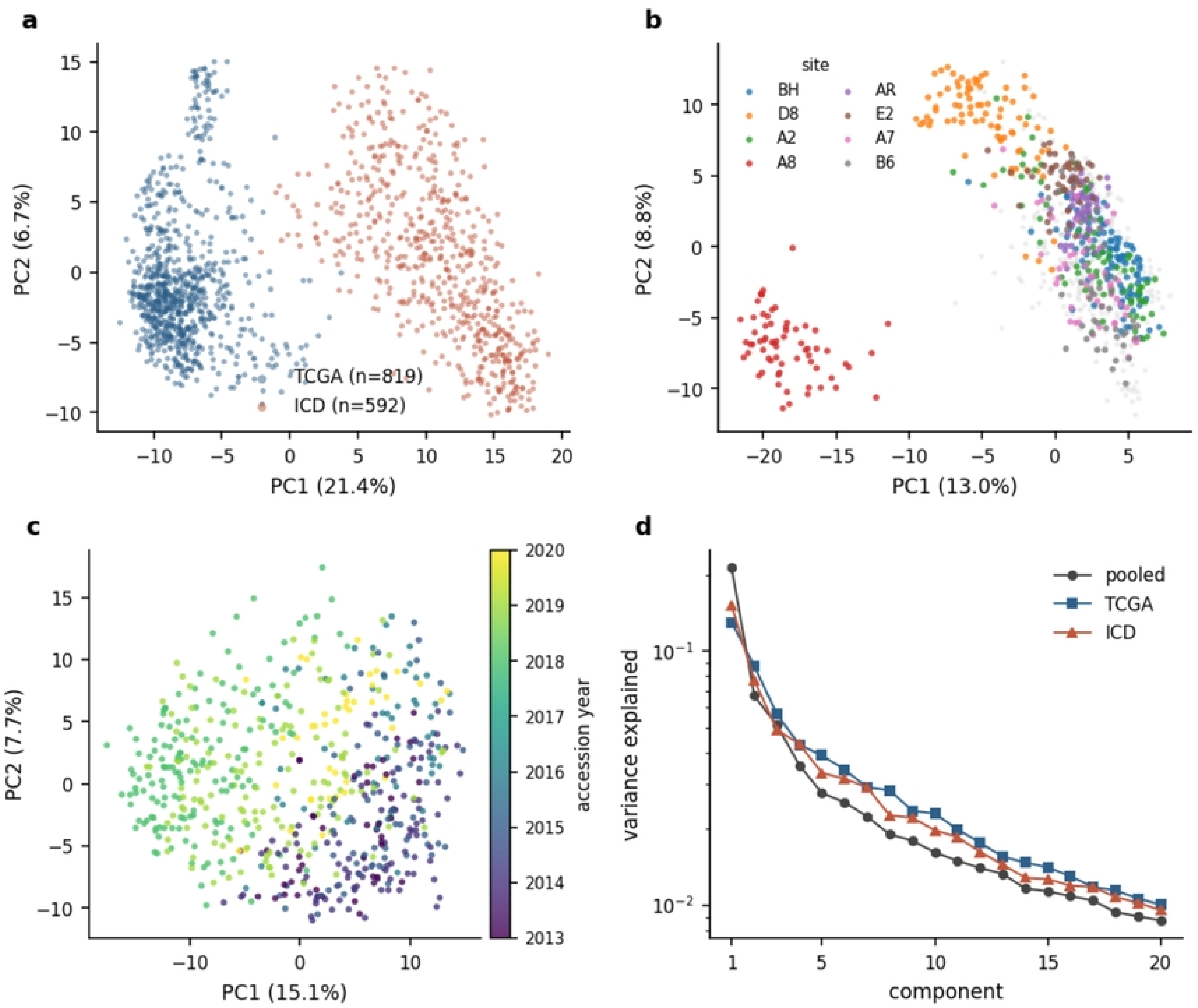
Structure in slide-level UNI features. (a) Pooled PCA of mean patch features: TCGA (n = 819) and ICD (n = 592) separate completely (AUC 1.000, case-grouped cross-validation). (b) TCGA only, colored by the eight largest tissue source sites, with other sites in gray; site explains 88.7% of PC1 variance. (c) ICD only, colored by accession year; year explains 60.9% of PC1 variance. (d) Scree plots for the pooled, TCGA-only and ICD-only fits.

Even so, the two cohorts varied in partly the same ways. The median principal angle between their top-10 subspaces was 72.0°, against 85.5° for random subspaces (p < 0.002), where a smaller angle means more overlap. The cohort difference is therefore best described as a large shift within a partly shared space.

ICD tissue also fitted the TCGA tissue groups less closely (S8 Fig). The mean distance to the assigned group was 1.15 times larger for ICD slides. Across six clustering settings, 93.6% to 99.7% of ICD slides lay beyond the 95th percentile of TCGA slides. ICD slides also contained a less varied mix of groups than TCGA slides of similar tissue area (entropy 1.119 against 1.358, p = 6.4 × 10⁻³).

### Pathologist review of attention heatmaps

Fig 7 shows attention heatmaps for two ER-positive slides, one from each cohort. On the TCGA slide, high attention fell mainly on the cell-dense part of the section. On the ICD slide, high and low attention were spread across most of the section.

**Fig 7.**
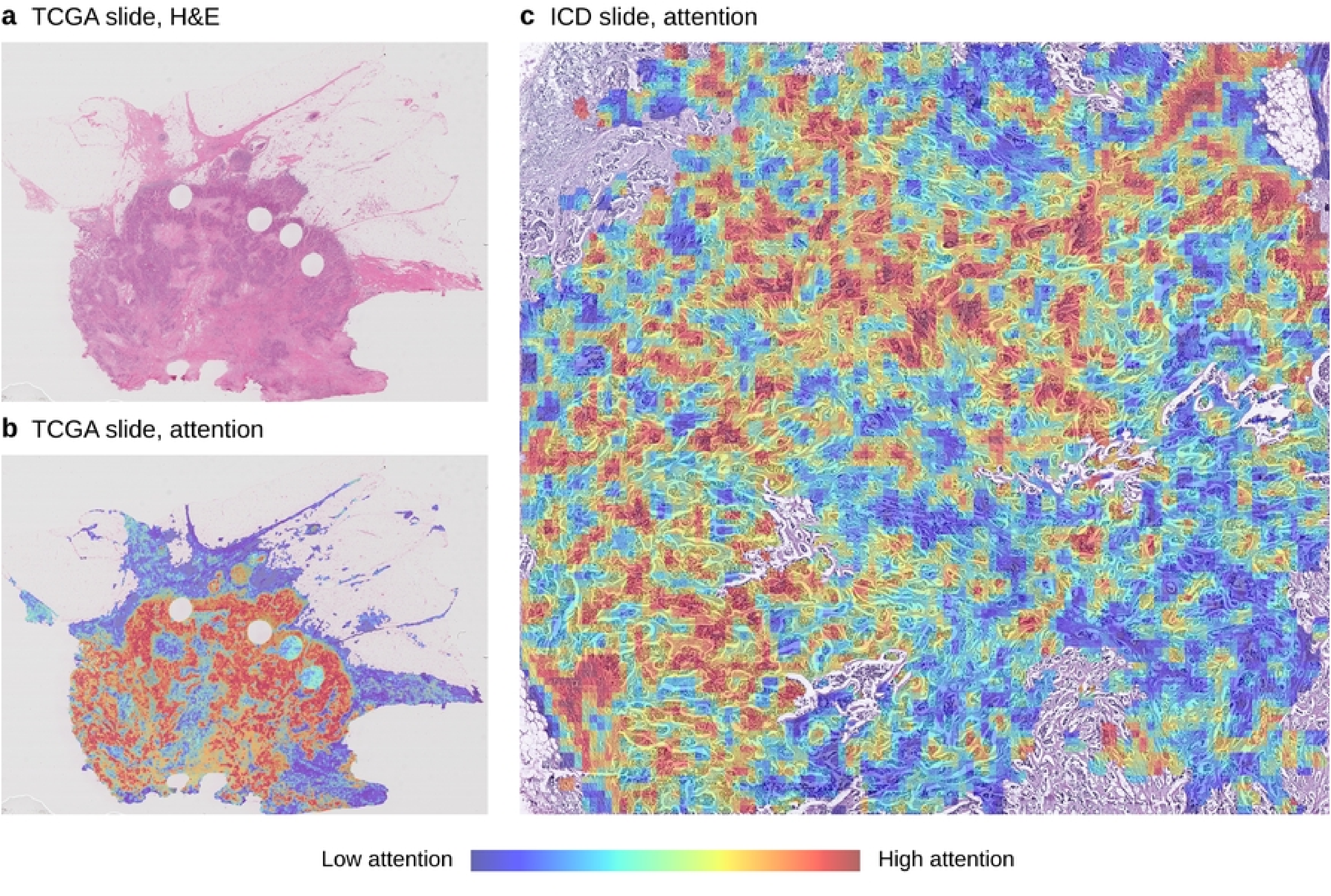
Attention heatmaps of two ER-positive slides. (a) H&E image and (b) attention heatmap of a TCGA slide (TCGA-3C-AALI). (c) Attention heatmap of an ICD slide, from the final ER classifier. Warm colors mark high attention and cool colors low attention, scaled within each slide. Tissue without color was not included in the patches. We chose these slides as clear examples, not at random, and they were not among the eight that the pathologist reviewed. A heatmap shows where a model looked, not whether its prediction was correct.

The pathologist reviewed eight other slides (S6 Table). From the H&E image alone, the pathologist chose “cannot determine from H&E” for receptor status on all eight, including the four rated adequate for assessment. With no positive or negative call, we cannot calculate agreement with the models or with the routine labels.

The pathologist rated the highlighted areas 4 out of 5 for plausibility on every slide. This includes the three ICD slides that the models got wrong; for each of these, the pathologist marked the cause of the error as unclear. On the three TCGA slides where the highest-attention patches were shown, the pathologist described them as representative or mostly representative of the tumor. Asked whether such a heatmap would change confidence in a prediction, the pathologist answered that it would increase it, because it highlights significant areas. Asked whether attention differed between the cohorts, the pathologist answered that slide quality and staining do matter. Asked what a heatmap would need to show to be informative rather than decorative, the pathologist named what the model focuses on, why it focuses there and whether that area is relevant.

## Discussion

### Principal findings

Models trained only on TCGA-BRCA predicted ER, PR and FISH-resolved HER2 status better than chance in a Nepali archive with a different population, scanner, staining and laboratory workflow. The signal is real but moderate. With recalibration on local cases and prospective testing, models like these could help decide which cases to send for IHC first.

The AUC for ER fell from 0.933 on TCGA to 0.747 on ICD at slide level. A drop like this is expected when models meet data from a new setting [24,25]. Part of it comes from our design: the validation set was also used to choose the checkpoint, and the same hospitals appeared on both sides of the TCGA split. Both likely make the TCGA figure optimistic, so the true drop is probably smaller than these numbers suggest.

### Comparison with the Haitian study and with earlier work

The closest study, from Haiti, saw a similar drop. Its TCGA-trained ER model fell from 0.846 to 0.671, and a model trained on 3,448 local slides reached 0.790 [29]. The two studies used different encoders, validation designs and specimens, so their figures should not be ranked. Together they show what to expect when TCGA-trained models meet an archive from a low- or middle-income country, and that local data can recover part of the loss. Our study adds evidence on PR, HER2 and calibration.

Our AUCs are lower than the best published figures for ER [11,17]. Many of those come from internal tests, research cohorts or tissue microarrays, not from a routine clinical archive. Our ER training set of 673 slides is also small next to the 19,845 slides from 7,950 patients that Shamai et al. used for development and validation [8].

### HER2 under two label definitions

The FISH-resolved HER2 model did better than the IHC-only model, but this is not a clean comparison. The two were trained on different slide sets, the ICD test set has almost no IHC 2+ cases, and the IHC-only checkpoint came from the first pass through the data. Much of the gap may come from which checkpoint was kept, not from how the label was defined.

### The prevalence difference

Fewer ICD tumors were hormone receptor positive, which agrees with earlier reports from Nepal. In those, 64% of tumors were ER- and PR-negative [30], 48% were ER-positive [31] and 32% were triple-negative [32]. Triple-negative disease is also common in India [33]. Referral patterns, changes over time and false-negative staining from poor fixation [3] are other possible explanations, and this study cannot separate them from a true population difference.

Prevalence also affects every result that depends on a threshold, so a model can rank cases well while its accuracy looks poor [28]. In a new laboratory, both the probabilities and the threshold would need adjusting on a modest local sample with IHC results [40]. Until then, the scores are best used to rank slides. They should not be read as the probability that a tumor is positive.

### What the feature space shows

The strongest pattern in the UNI features is where and when a slide was made, not receptor biology. Others have found the same in convolutional networks [25] and foundation models [26,27]. Within TCGA, the hospital effect is a shift that simple centering removes. The difference between cohorts is harder to remove, but the cohorts still share part of the space, so domain alignment is worth testing.

These findings may help explain why performance dropped on ICD, but we have not shown that slides further from TCGA are the ones the models get wrong. Whether the receptor models use hospital information also remains an open question.

### What the pathologist review adds

The pathologist did not assign a receptor status from H&E on any of the eight slides, which is what routine practice would lead us to expect, since receptor status is read from IHC [3–5]. This is also why a model that finds a signal in the same stain could be useful. It should not be taken to mean that the models outperform a pathologist, however, because the images were shown at reduced size and making a call was optional.

The highlighted areas were judged plausible, which suggests that on these slides the models look at relevant tissue and not at artifacts. However, the slides the models got wrong were rated exactly like the others, and the pathologist said a heatmap would increase confidence. A convincing heatmap could therefore raise trust in a wrong result. Hence, heatmaps should be presented as a record of where the model looked, not as evidence that its answer is right.

### Implications for practice

These models could support receptor testing but not replace it. They could flag cases where predicted and reported status disagree [8], or help decide which untested archived cases to test first. Any such use would need local recalibration, a threshold chosen on local data and continued monitoring.

### Limitations

Three limitations bear directly on the main findings. First, the test set has almost no IHC 2+ cases, so both HER2 results probably look better than they would in routine use. Second, the external cohort is one archive of modest size in one country, and performance may differ elsewhere. Third, which cases were tested for receptors may depend on factors we could not examine. We compared performance only between two accession periods (S8 Table), and did not analyze it by patient age, tumor grade, histological type or specimen type.

Other limitations affect how we explain the results, not whether the models carry a signal. The cohorts differ in patch scale, patch cap, compression, segmentation and tissue quantity. Segmentation missed some tissue on ICD slides (Fig 7c), and we applied no stain normalization [41]. We therefore cannot say why performance dropped, but the signal was there despite these differences. The single split, the checkpoint selection and the shared hospitals could inflate the internal AUCs, and so make the drop look larger. They could not inflate the external AUCs, which were measured on slides and labels that played no part in development. Choosing thresholds on the test set affects sensitivity, specificity, accuracy and κ at those thresholds, but not the AUCs, the calibration or the results at the default threshold of 0.5. We could not check calibration on TCGA. Labels came from routine reporting without central review. Label errors unrelated to the model scores would be expected to lower the external AUCs, not raise them.

The pathologist review was small and exploratory. One pathologist, who is an author of this study and had also worked at ICD, read eight reduced-size images once, knew the recorded status before rating plausibility and gave every slide the same rating. We make no general claim about interpretability, and we still cannot compare the models with a pathologist’s reading of H&E. Removing the review would change no performance estimate.

### Future work

Several next steps follow from this work. Running the saved checkpoints on the TCGA validation split would give a threshold chosen during development and confidence intervals for the internal AUCs, and the HER2 comparison can be repeated with checkpoints chosen on validation AUC. Extracting TCGA features again at a matched physical scale would remove the main confound. The ICD registry holds about 560 further labeled cases from 2017 and 2021 to 2025, which would allow local recalibration and adaptation, as in the Haitian study [29]. The heatmap review should be repeated with several independent pathologists and a larger random sample of full-resolution slides. The recorded status should be hidden, and each reader should make a positive or negative call.

## Conclusions

Models trained on public, mainly North American breast cancer slides could still predict ER, PR and FISH-resolved HER2 status in the routine H&E archive of a Nepali diagnostic laboratory, with no adaptation. The signal survived a 31-point difference in hormone receptor positivity that cut-offs did not explain. It is moderate, the scores need adjusting on local cases, and the image features mostly record where and when slides were made. Models meant for resource-limited settings should be tested on slides from those settings before anyone relies on them.

## Data Availability

All relevant data are within the manuscript and its Supporting Information files.

## Acknowledgments

We thank the staff of the Center for Molecular Dynamics Nepal, Apex Bionet Pty Ltd and Intrepid Cancer Diagnostics. The results shown here are in part based upon data generated by the TCGA Research Network (https://www.cancer.gov/tcga).

## Declarations

### Data availability

TCGA-BRCA whole-slide images and clinical data are available from the NCI Genomic Data Commons (https://portal.gdc.cancer.gov). ICD slides and receptor data cannot be shared publicly because of the patient confidentiality under the NHRC approval and the data-sharing agreement; they are available to qualified researchers on request. Contact: Rajesh Man Rajbhandari, Center for Molecular Dynamics Nepal.

### Code availability

The analysis code will be deposited in a public GitHub repository, archived on Zenodo with a DOI, upon acceptance. During peer review, it is available to the editors and reviewers on request.

### Protocol and registration

The study protocol was approved by the Nepal Health Research Council (NHRC 416/2026) but was not published separately; all methods are reported in this article and S1 Text. The study was not registered.

### Patient and public involvement

Patients and the public were not involved in the design, conduct, reporting or dissemination of this study.

## Supporting information

**S1 Checklist. TRIPOD+AI checklist.**

**S1 Fig. CLAM tissue segmentation on a representative slide.**

**S2 Fig. Patch coordinates, plotted alone and overlaid on thumbnails, for six representative TCGA slides from different extraction batches.**

**S3 Fig. ICD label yield by accession year.** Labeled slides (test set) and slides without a receptor result for each accession year, with the label yield above each bar. No slides from 2017 were digitized.

**S4 Fig. Calibration summary on the ICD cohort.** (a) Observed positive rate against mean predicted probability. (b) Calibration slope with 95% confidence interval. (c) Brier score of each model against a reference that gives every slide the cohort’s positive rate. (d) Observed positive rate among slides with the most extreme ER and PR scores, against the range implied by the score.

**S5 Fig. Summary of the feature-space analysis.** (a) Cross-validated AUCs for identifying cohort, TCGA tissue source site and ICD accession year. (b) Variance in leading principal components explained by site or year (η²). (c) Median principal angle between the cohorts’ top-10 subspaces, before and after removing site and year means, against random subspaces. (d) Mean distance to the assigned TCGA morphotype. (e) Morphotype entropy on tissue-area-matched slides.

**S6 Fig. UMAP projection of slide-level UNI features**, colored by cohort, TCGA tissue source site, ICD accession year and dominant morphotype. The projection comes from the rerun inventory (859 TCGA and 592 ICD slides; S5 Table). Slides from TCGA tissue source site A8 (66 slides, spread across five extraction batches) form a separate cluster, consistent with the site effect reported in the main text. Distances between clusters in a UMAP projection are not quantitatively meaningful; the figure illustrates structure established statistically in the main text.

**S7 Fig. ROC curves of the four classifiers on the ICD cohort.**

**S8 Fig. Transfer of TCGA-derived tissue morphotypes to the ICD cohort. S1 Table. Model and training configuration.**

**S2 Table. ICD label yield by accession year.**

**S3 Table. Slide-level two-by-two counts, predictive values and direction of disagreement on the ICD cohort.**

**S4 Table. ICD receptor calls by recorded staining percentage.**

**S5 Table. Reproduction of the feature-space analysis in a later, complete run, and with capped features.**

**S6 Table. Pathologist review of attention heatmaps on eight slides. S7 Table. Structure in the slide-level feature space.**

**S8 Table. Case-level AUC by accession period on the ICD cohort. S1 Text. Extended methods and results.**

## References

1. Bray F, Laversanne M, Sung H, Ferlay J, Siegel RL, Soerjomataram I, et al. Global cancer statistics 2022: GLOBOCAN estimates of incidence and mortality worldwide for 36 cancers in 185 countries. CA Cancer J Clin. 2024;74(3):229–263. doi: 10.3322/caac.21834

2. Loibl S, Poortmans P, Morrow M, Denkert C, Curigliano G. Breast cancer. Lancet. 2021;397(10286):1750-1769. doi: 10.1016/S0140-6736(20)32381-3

3. Allison KH, Hammond MEH, Dowsett M, McKernin SE, Carey LA, Fitzgibbons PL, et al. Estrogen and progesterone receptor testing in breast cancer: ASCO/CAP guideline update. J Clin Oncol. 2020;38(12):1346–1366. doi: 10.1200/JCO.19.02309

4. Wolff AC, Somerfield MR, Dowsett M, Hammond MEH, Hayes DF, McShane LM, et al. Human epidermal growth factor receptor 2 testing in breast cancer: ASCO-College of American Pathologists guideline update. J Clin Oncol. 2023;41(22):3867–3872. doi: 10.1200/JCO.22.02864

5. Wolff AC, Hammond MEH, Allison KH, Harvey BE, Mangu PB, Bartlett JMS, et al. Human epidermal growth factor receptor 2 testing in breast cancer: American Society of Clinical Oncology/College of American Pathologists clinical practice guideline focused update. J Clin Oncol. 2018;36(20):2105–2122. doi: 10.1200/JCO.2018.77.8738

6. Wilson ML, Fleming KA, Kuti MA, Looi LM, Lago N, Ru K. Access to pathology and laboratory medicine services: a crucial gap. Lancet. 2018;391(10133):1927–1938. doi: 10.1016/S0140-6736(18)30458-6

7. Sayed S, Cherniak W, Lawler M, Tan SY, El Sadr W, Wolf N, et al. Improving pathology and laboratory medicine in low-income and middle-income countries: roadmap to solutions. Lancet. 2018;391(10133):1939–1952. doi: 10.1016/S0140-6736(18)30459-8

8. Shamai G, Schley R, Cretu A, Neoran T, Sabo E, Binenbaum Y, et al. Clinical utility of receptor status prediction in breast cancer and misdiagnosis identification using deep learning on hematoxylin and eosin-stained slides. Commun Med (Lond). 2024;4:276. doi: 10.1038/s43856-024-00695-5

9. Couture HD, Williams LA, Geradts J, Nyante SJ, Butler EN, Marron JS, et al. Image analysis with deep learning to predict breast cancer grade, ER status, histologic subtype, and intrinsic subtype. NPJ Breast Cancer. 2018;4:30. doi: 10.1038/s41523-018-0079-1

10. Rawat RR, Ortega I, Roy P, Sha F, Shibata D, Ruderman D, et al. Deep learned tissue “fingerprints” classify breast cancers by ER/PR/Her2 status from H&E images. Sci Rep. 2020;10:7275. doi: 10.1038/s41598-020-64156-4

11. Naik N, Madani A, Esteva A, Keskar NS, Press MF, Ruderman D, et al. Deep learning-enabled breast cancer hormonal receptor status determination from base-level H&E stains. Nat Commun. 2020;11:5727. doi: 10.1038/s41467-020-19334-3

12. Gamble P, Jaroensri R, Wang H, Tan F, Moran M, Brown T, et al. Determining breast cancer biomarker status and associated morphological features using deep learning. Commun Med (Lond). 2021;1:14. doi: 10.1038/s43856-021-00013-3

13. Wang M, Wang T, Cong F, Lu C, Xu H. Double-tier attention based multi-label learning network for predicting biomarkers from whole slide images of breast cancer. In: Medical Image Computing and Computer Assisted Intervention – MICCAI 2024. Lecture Notes in Computer Science, vol 15001. Cham: Springer; 2024. p. 91–101. doi: 10.1007/978-3-031-72378-0_9

14. Tafavvoghi M, Sildnes A, Rakaee M, Shvetsov N, Bongo LA, Busund LR, et al. Deep learning-based classification of breast cancer molecular subtypes from H&E whole-slide images. J Pathol Inform. 2025;16:100410. doi: 10.1016/j.jpi.2024.100410

15. Gan J, Wang H, Yu H, He Z, Zhang W, Ma K, et al. Focalizing regions of biomarker relevance facilitates biomarker prediction on histopathological images. iScience. 2023;26(10):107243. doi: 10.1016/j.isci.2023.107243

16. Wagner SJ, Reisenbüchler D, West NP, Niehues JM, Zhu J, Foersch S, et al. Transformer-based biomarker prediction from colorectal cancer histology: a large-scale multicentric study. Cancer Cell. 2023;41(9):1650–1661.e4. doi: 10.1016/j.ccell.2023.08.002

17. Høibø M, Spiske U, Pedersen A, Ytterhus B, Akslen LA, Wik E, et al. Predicting estrogen receptor status from HE-stained breast cancer slides using artificial intelligence. Front Med (Lausanne). 2025;12:1593143. doi: 10.3389/fmed.2025.1593143

18. Ntelemis F, Wolf S, Bass C, Geraldes A, Schmidt J, Kumar N, et al. Multi-site validation of an AI-based biomarker test for determining ER, PR, and HER2 status from H&E-stained breast cancer slides. ESMO Real World Data Digit Oncol. 2026;12:100702. doi: 10.1016/j.esmorw.2026.100702

19. Ilse M, Tomczak JM, Welling M. Attention-based deep multiple instance learning. In: Proceedings of the 35th International Conference on Machine Learning. PMLR. 2018;80:2127-2136.

20. Lu MY, Williamson DFK, Chen TY, Chen RJ, Barbieri M, Mahmood F. Data-efficient and weakly supervised computational pathology on whole-slide images. Nat Biomed Eng. 2021;5(6):555–570. doi: 10.1038/s41551-020-00682-w

21. Chen RJ, Ding T, Lu MY, Williamson DFK, Jaume G, Song AH, et al. Towards a general-purpose foundation model for computational pathology. Nat Med. 2024;30(3):850–862. doi: 10.1038/s41591-024-02857-3

22. Oquab M, Darcet T, Moutakanni T, Vo H, Szafraniec M, Khalidov V, et al. DINOv2: learning robust visual features without supervision. Trans Mach Learn Res. 2024. arXiv:2304.07193

23. Cancer Genome Atlas Network. Comprehensive molecular portraits of human breast tumours. Nature. 2012;490(7418):61–70. doi: 10.1038/nature11412

24. Stacke K, Eilertsen G, Unger J, Lundström C. Measuring domain shift for deep learning in histopathology. IEEE J Biomed Health Inform. 2021;25(2):325–336. doi: 10.1109/JBHI.2020.3032060

25. Howard FM, Dolezal J, Kochanny S, Schulte J, Chen H, Heij L, et al. The impact of site-specific digital histology signatures on deep learning model accuracy and bias. Nat Commun. 2021;12:4423. doi: 10.1038/s41467-021-24698-1

26. de Jong ED, Marcus E, Teuwen J. Current pathology foundation models are unrobust to medical center differences. arXiv:2501.18055 [Preprint]. 2025.

27. Kömen J, de Jong ED, Hense J, Marienwald H, Dippel J, Naumann P, et al. Towards robust foundation models for digital pathology. Nat Commun. 2026;17:5218. doi: 10.1038/s41467-026-73923-2

28. Kleppe A. Area under the curve may hide poor generalisation to external datasets. ESMO Open. 2022;7(2):100429. doi: 10.1016/j.esmoop.2022.100429

29. Pulido-Arias D, Henderson R, Patel M, Millien C, Lormil J, Jose MD, et al. ESPWA: a deep learning tool to inform precision-based use of endocrine therapy in resource-limited settings. bioRxiv [Preprint]. 2025 [version posted 2026 Apr 21]. doi: 10.1101/2025.08.27.672012

30. Acharya SC, Jha AK, Manandhar T. Clinical profile of patients presenting with breast cancer in Nepal. Kathmandu Univ Med J (KUMJ). 2012;10(39):3–7. doi: 10.3126/kumj.v10i3.8009

31. Pun Magar CB, Pandey G, Uprety S, Dhungana I, Jha N. Immunohistochemical analysis of breast cancer at BP Koirala Memorial Cancer Hospital Nepal. Nepalese J Cancer. 2023;7(1):17–23. doi: 10.3126/njc.v7i1.59997

32. Hirachan S, Singh YP. Prevalence of molecular subtypes of breast cancer in a university hospital of Nepal. J Inst Med Nepal. 2020;42(1):75 [abstract]. doi: 10.59779/jiomnepal.1095

33. Sandhu GS, Erqou S, Patterson H, Mathew A. Prevalence of triple-negative breast cancer in India: systematic review and meta-analysis. J Glob Oncol. 2016;2(6):412–421. doi: 10.1200/JGO.2016.005397

34. Collins GS, Moons KGM, Dhiman P, Riley RD, Beam AL, Van Calster B, et al. TRIPOD+AI statement: updated guidance for reporting clinical prediction models that use regression or machine learning methods. BMJ. 2024;385:e078378. doi: 10.1136/bmj-2023-078378

35. Grossman RL, Heath AP, Ferretti V, Varmus HE, Lowy DR, Kibbe WA, et al. Toward a shared vision for cancer genomic data. N Engl J Med. 2016;375(12):1109–1112. doi: 10.1056/NEJMp1607591

36. Janowczyk A, Zuo R, Gilmore H, Feldman M, Madabhushi A. HistoQC: an open-source quality control tool for digital pathology slides. JCO Clin Cancer Inform. 2019;3:1–7. doi: 10.1200/CCI.18.00157

37. Goode A, Gilbert B, Harkes J, Jukic D, Satyanarayanan M. OpenSlide: a vendor-neutral software foundation for digital pathology. J Pathol Inform. 2013;4:27. doi: 10.4103/2153-3539.119005

38. Saito T, Rehmsmeier M. The precision-recall plot is more informative than the ROC plot when evaluating binary classifiers on imbalanced datasets. PLoS One. 2015;10(3):e0118432. doi: 10.1371/journal.pone.0118432

39. Youden WJ. Index for rating diagnostic tests. Cancer. 1950;3(1):32–35. doi: 10.1002/1097-0142(1950)3:1<32::AID-CNCR2820030106>3.0.CO;2-3

40. Van Calster B, McLernon DJ, van Smeden M, Wynants L, Steyerberg EW. Calibration: the Achilles heel of predictive analytics. BMC Med. 2019;17:230. doi: 10.1186/s12916-019-1466-7

41. Tellez D, Litjens G, Bándi P, Bulten W, Bokhorst JM, Ciompi F, et al. Quantifying the effects of data augmentation and stain color normalization in convolutional neural networks for computational pathology. Med Image Anal. 2019;58:101544. doi: 10.1016/j.media.2019.101544

